# Developing an Interactive Decision-Support App for Patients with Chronic Disorders

**DOI:** 10.64898/2026.12.16.26370637

**Authors:** Celine Chen, Rebecca Burstein, Liam Cawood, Akshada Parulekar, Christopher Martucci, Zhiyuan Chen, Josephine Hoh

## Abstract

**Background:** An interactive decision-support app allows patients with chronic conditions to monitor their own medical measurements between doctor visits by turning daily fluctuating clinical indications into personalized guidance. Many existing tools still passively record data, rather than proactively communicating with patients in a low-burden manner. Type 2 Diabetes (T2D) accounts for one of the most prevalent health issues globally. Improved mobile apps for T2D can increase patients’ awareness of their blood sugar and other relevant vital statistics.

**Objective:** To develop a rule-based digital intervention framework for T2D and, using simulated clinical data, verify its rule outputs and compare notification burden across three blood pressure notification strategies.

**Methods:** A Python-based rule engine was developed using individualized health targets, safety priorities, and predefined patient-facing messages. We generated 2,700 health records for 30 synthetic patients over 30 days. Evaluation included 32 predefined verification cases and a full-cohort simulation. Three blood pressure (BP) notification strategies were compared using 901 synthetic BP measurements: a 24-hour cooldown (Policy A), a 72-hour cooldown (Policy B), and an episode-based approach (Policy C).

**Results:** All 32 verification cases produced the expected rule outputs. The revised engine generated 841 push notifications, including 629 BP reminders. All five glucose readings below 70 mg/dL triggered safety notifications, and no low-glucose alerts were generated for readings at or above 70 mg/dL. Policies A, B, and C generated 629, 247, and 137 BP notifications, respectively. Compared with Policy A, Policies B and C reduced notifications by 60.7% and 78.2%, while all three strategies provided at least one notification for each of the 61 algorithm-defined elevated BP episodes.

**Conclusions:** The framework produced expected rule outputs and traceable decisions under simulated conditions. Alternative notification strategies reduced message frequency, but these findings do not establish clinical effectiveness or patient safety. Clinical review and evaluation with real patients are needed before clinical use.

## 1. Introduction

With technological advances, interactive digital medical monitoring devices have become popular and easy to use. These tools can translate clinical evidence into plain language, compare treatment options, and help patients clarify personal preferences, thereby reducing decisional conflict and regret. Thus, patients can share timely decision-making with their doctors. The effects of chronic conditions, whether mild or severe are rarely experienced only in a doctor’s office. Mobile apps allow patients to obtain continuous support between doctor visits and can record symptoms to detect early warning signs of severe illness.

In the United States, type 2 diabetes (T2D) is one of the most common chronic disorders. About 38 million people out of the 40.10 million Americans or 12% of the population living with T2D. Globally, around 830 million people (14% of adults) have diabetes, with the vast majority having type 2. Compared with other major chronic diseases, T2D is particularly complex because it often occurs alongside obesity (affecting about 40% of U.S. adults), high blood pressure (affecting 1 in 3 adults), high cholesterol, and arthritis (affecting 1 in 5 adults), https://www.cdc.gov/diabetes/php/data-research/index.html.

Managing T2D requires patients to monitor their glucose levels, follow medication plans, and respond to changes in their health. For older adults, these tasks may be more challenging due to multiple chronic conditions, cognitive changes, and functional limitations. The American Diabetes Association (ADA) recommends individualized treatment targets for older adults based on overall health, functional status, and risk of hypoglycemia [1, 2]. These recommendations highlight the importance of considering patient characteristics rather than applying the same management approach to everyone.

Digital technologies can support diabetes self-management by providing feedback based on patient-generated health data. Greenwood et al. reviewed evidence on technology-enabled diabetes self-management education and support and discussed the role of digital tools in ongoing diabetes management [3]. However, the specific needs of older adults should also be considered when designing digital solutions. Liu et al. summarized interface design recommendations for older adults and identified reminders, personalized interventions, and health education as common features of mobile health applications [4]. These findings support using digital tools to present health information in a simpler and more accessible way.

Another important consideration is how and when notifications should be delivered. Repeated notifications may not always provide additional useful information. Previous studies have discussed alert fatigue and the importance of prioritizing messages in clinical decision support systems [5, 6]. Although these studies mainly focused on systems used by clinicians, they raise relevant questions about repeated notifications in patient-facing interventions. For example, it is important to consider not only whether a health measurement should trigger a notification, but also whether it should be sent immediately, delayed, or withheld when a higher-priority message is present.

This study developed a rule-based digital intervention framework for older adults with T2D. The framework uses synthetic patient profiles, individualized health targets, and safety rules to generate patient-facing messages based on health measurements. Three profiles of adults younger than 65 years were also included to test the rule engine. A rule-based approach was chosen to make the decisions transparent and traceable to predefined conditions. The system also separates the decision process from the messages presented to patients.

This study had three objectives. The first was to develop and refine a rule-based intervention engine with individualized targets and safety priorities. The second was to evaluate the system using predefined test scenarios and a reproducible synthetic patient cohort. The third was to compare blood pressure notification strategies in terms of notification frequency and the coverage of elevated blood pressure episodes. The evaluation focused on software behavior under simulated conditions rather than clinical effectiveness or patient outcomes.

## 2. Methods

### 2.1 Study Design and System Framework

This study developed and evaluated a Python-based, rule-based digital intervention system for type 2 diabetes (T2D) management. The system was designed to convert patient health data into messages according to predefined rules. Synthetic data were used to develop and evaluate the system without involving real patients or clinical records.

The system includes the following components: synthetic data generation, patient classification, individualized health targets, rule evaluation, notification management, and patient-facing messages. An SQLite database was used to store synthetic patient profiles, health measurements, and rule decisions. The main simulation used reproducible patient records and generated detailed information about rule decisions.

The system separates health-related decisions from message presentation. The rule engine determines whether a notification should be sent, while the patient-facing messages use predefined text templates. A Streamlit interface was developed to demonstrate selected patient scenarios and simulation results. This interface is a research prototype and is not intended for clinical use.

### 2.2 Synthetic Patient Population and Data Generation

To evaluate the system under controlled and reproducible conditions, we created a synthetic population of 30 patients followed over 30 days using a fixed random seed of 5632026. Three glucose readings were scheduled for each patient per day: fasting, two hours after a meal, and at bedtime. This produced 2,700 health records.

Of the 30 synthetic patients, 27 were aged 65 years or older. Based on their generated health characteristics, 10 were classified as healthy, 11 as complex, and six as very complex. The remaining three patients were younger than 65 years and were included to test the standard-adult pathway.

Patient profiles included age, chronic conditions, cognitive status, functional limitations, body mass index (BMI), family history, and other characteristics. Health records included glucose readings, medication adherence, activity level, symptoms, and when available, blood pressure (BP).

Patient health status and glucose readings were varied to represent different diabetes management scenerios. The ADA Standards of Care recommend individualized management based on health status and clinical conditions [1, 2, 7]. Huang et al. identified different health-status classes among older adults with T2D and reported differences in complication risks across these classes [8]. Handa et al. reported an association between glycemic variability and time spent below the target glucose range in older adults with T2D [9]. These studies provide clinical context for including different patient profiles, glucose variation, and hypoglycemia-related safety scenarios in the simulation. However, patient characteristics, glucose and BP variations, and differences by measurement time were generated using predefined research assumptions rather than distributions estimated from actual patient data. Therefore, the synthetic data were designed to evaluate system behavior under selected scenarios rather than reproduce actual patient trajectories.

BP measurements were included in 900 scheduled morning records. One additional afternoon BP measurement was assigned to an existing record to test repeated notifications. This resulted in 901 BP observations without changing the total number of health records.

Eight existing records were also intentionally modified to create specific scenarios, including low glucose with missed medication, severe low glucose with confusion, markedly elevated glucose, missing measurements, and repeated elevated BP. These scenarios were used to evaluate the system’s responses under selected conditions.

### 2.3 Patient Classification and Individualized Targets

Patients were classified into four health-status groups: standard adults, healthy older adults, complex older adults, and very complex older adults. Classification was based on age, chronic conditions, cognitive status, functional limitations, and factors such as long-term care or end-stage illness.

The classification approach was informed by the ADA Standards of Care in Diabetes—2026 [1]. However, this study used simplified, study-specific criteria that have not been clinically validated.

Patients younger than 65 years were assigned to the standard-adult group. Those aged 65 years or older, patients were first classified as very complex if their profile indicated long-term care, end-stage illness, moderate-to-severe cognitive impairment, or at least two activities of daily living (ADL) impairments. The remaining older patients were classified as complex if they had at least three chronic conditions, mild-to-moderate cognitive impairment, or at least two instrumental activities of daily living (IADL) impairments. All other older patients were classified as healthy older adults. These rules were study-specific adaptations of the ADA framework [1].

Glucose targets were assigned according to each patient’s health-status group and measurement timing. The system used ADA-informed fasting, premeal, and bedtime targets [1, 2]. Some additional targets, including post-meal glucose thresholds for older-adult groups and the standard-adult bedtime target, were defined as research assumptions rather than direct ADA recommendations.

Low glucose was evaluated separately from individualized targets. Glucose readings below 70 mg/dL triggered hypoglycemia-related rules, and readings below 54 mg/dL triggered a more urgent low-glucose response [2]. This allowed the system to identify readings below an individual’s target without automatically classifying them as hypoglycemia.

BP thresholds were assigned according to the programmed health-status groups, and were informed by ADA recommendations for older adults and general BP management in diabetes [1, 7].

BMI and family history were retained as patient characteristics but were not used as independent triggers for the main intervention rules.

The programmed glucose targets and BP thresholds for each health-status group are summarized in Table 1.

**Table 1.** Programmed Glucose Targets and Blood Pressure Thresholds by Health-Status Group.

| Health-status group | Fasting/preprandial glucose (mg/dL) | Bedtime glucose (mg/dL) | 2-hour postprandial glucose (mg/dL) | BP target (mmHg) |
|---|---|---|---|---|
| Standard adult | 80–130 | 80–180<sup>a</sup> | <180 | <130/80 |
| Healthy older adult | 80–130 | 80–180 | ≤180<sup>a</sup> | <130/80 |
| Complex older adult | 90–150 | 100–180 | ≤180<sup>a</sup> | <130/80 |
| Very complex older adult | 100–180 | 110–200 | ≤200<sup>a</sup> | <140/90 |

Notes: All values represent the targets and thresholds programmed in the research framework. Glucose and blood pressure targets for older-adult groups were informed by ADA 2026 Section 13 [1]. Standard-adult fasting/preprandial and postprandial glucose targets were informed by Section 6 [2], while the standard-adult blood pressure threshold was informed by Section 10 [7].
<sup>a</sup> These glucose targets were defined as operational research assumptions rather than direct ADA recommendations. They include the standard-adult bedtime target and the two-hour postprandial targets for older-adult groups.

The programmed blood pressure thresholds were used to identify above-target measurements in the simulation, not to diagnose hypertension or prescribe treatment. A reading was classified as above target when systolic pressure was greater than or equal to its programmed threshold or diastolic pressure was greater than or equal to its threshold.

### 2.4 Rule-Based Decision Engine and Notification Management

The rule engine evaluated each health record using the patient’s profile, current measurements, and notification history. The rules covered glucose management, hypoglycemia, medication adherence, BP, and selected activity-related messages.

Safety messages received the highest priority. This priority was intended to ensure that potentially urgent conditions were addressed before routine management suggestions and to avoid conflicting messages. For example, when low glucose and missed medication were reported simultaneously, the system prioritized the low-glucose safety message and suppressed the less urgent medication reminder. When confusion or inability to self-treat was recorded, an emergency assistance message took priority over all other advice.

Additional conditions were applied before generating activity suggestions. The ADA Standards of Care recommend regular physical activity for people with diabetes, individualized based on health status and potential complications [10]. Since the system did not include all clinical information needed to assess exercise suitability, it conservatively limited automated activity suggestions. A gentle activity message was considered only when glucose was above the patient’s selected target but no higher than 250 mg/dL, the patient was sedentary, no symptoms were reported, and the simulated activity eligibility flag was true. Otherwise, the suggestion was withheld, and the corresponding rule decision was recorded. The 250 mg/dL cutoff was used as a precautionary limit for automated messaging rather than as a clinical threshold indicating that physical activity was necessarily unsafe.

To limit repeated notifications, the rule engine used a 24-hour cooldown for routine BP reminders. It also limited the frequency of activity suggestions and the number of non-emergency messages sent for an individual reading.

Each rule decision was assigned one of three feature below:

1. Pushed: The message was selected for display to the patient.
2. Suppressed: The rule was triggered, but its message was withheld because of a higher-priority decision.
3. Logged: The condition or decision was recorded without sending a notification, such as when a cooldown was active.

These statuses were retained in the evaluation records so that the system’s decisions could be reviewed. Only pushed messages were displayed as patient-facing notifications.

All patient-facing messages in the evaluated system used predefined text templates. The main rules implemented in the revised engine are summarized in Table 2.

**Table 2.**
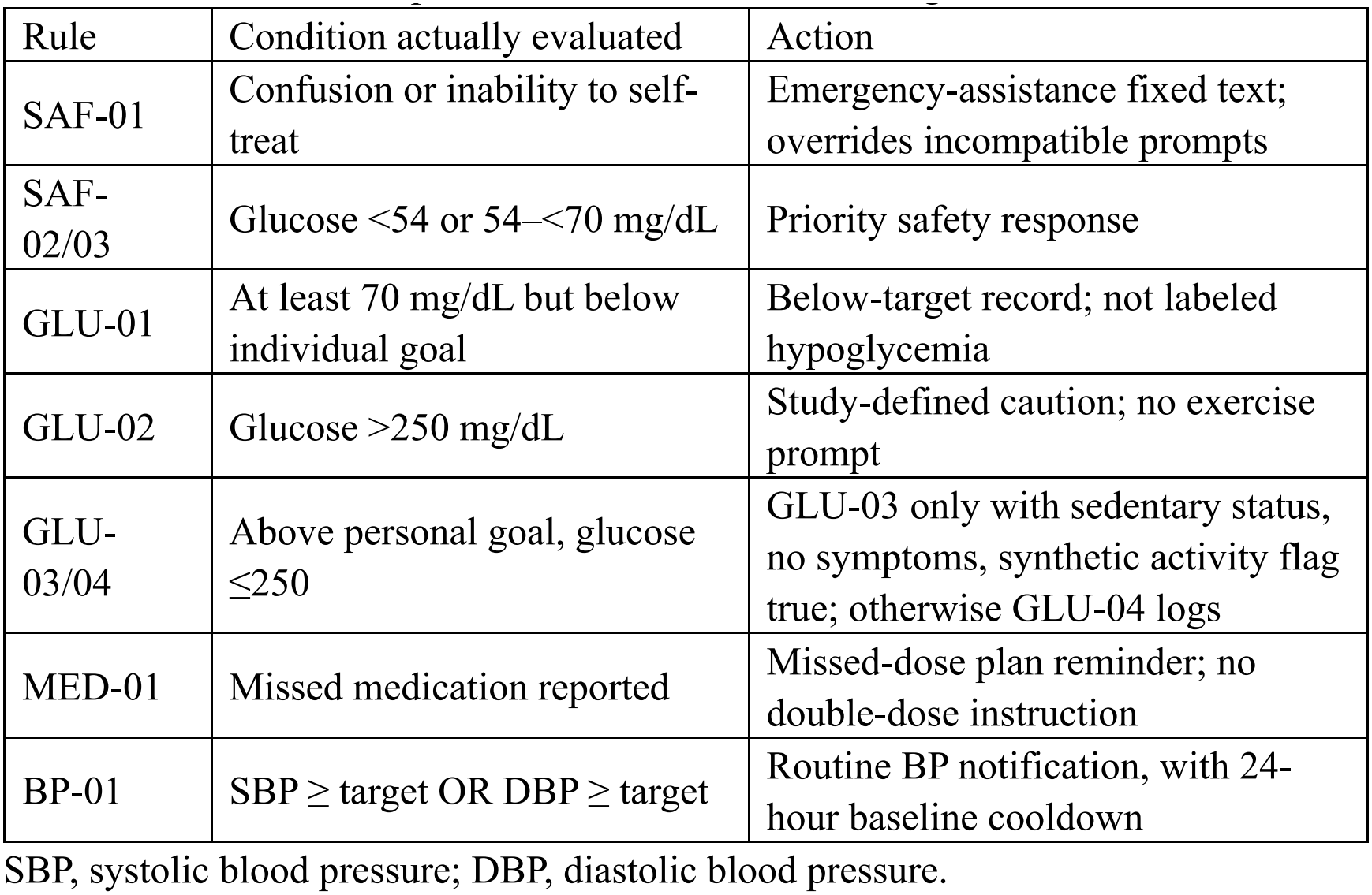
Selected rules implemented in the revised core engine.

| Rule | Condition actually evaluated | Action |
|---|---|---|
| SAF-01 | Confusion or inability to self-treat | Emergency-assistance fixed text; overrides incompatible prompts |
| SAF-02/03 | Glucose <54 or 54–<70 mg/dL | Priority safety response |
| GLU-01 | At least 70 mg/dL but below individual goal | Below-target record; not labeled hypoglycemia |
| GLU-02 | Glucose >250 mg/dL | Study-defined caution; no exercise prompt |
| GLU-03/04 | Above personal goal, glucose ≤250 | GLU-03 only with sedentary status, no symptoms, synthetic activity flag true; otherwise GLU-04 logs |
| MED-01 | Missed medication reported | Missed-dose plan reminder; no double-dose instruction |
| BP-01 | SBP ≥ target OR DBP ≥ target | Routine BP notification, with 24-hour baseline cooldown |

SBP, systolic blood pressure; DBP, diastolic blood pressure.

### 2.5 Rule Verification and Software Evaluation

The system was evaluated using 32 predefined test cases, with expected outputs documented separately from the rule engine’s results. These cases covered glucose thresholds, individualized targets, missing data, safety priorities, conflicting rules, activity eligibility, blood pressure thresholds, and notification cooldowns.

For each test case, the pushed, suppressed, and logged decisions were compared with the expected outputs. These tests checked whether the software followed the predefined research rules. They did not independently assess the clinical validity or safety of the recommendations.

The revised engine was then evaluated using the complete synthetic cohort of 2,700 health records. The evaluation included the number and types of rule decisions, including pushed notifications, suppressed messages, and logged events.

A descriptive comparison was also conducted between an earlier version of the system and the revised rule engine. To improve comparability, only records with available glucose measurements and a shared fasting or two-hour post-meal measurement type were included. This resulted in 1,782 comparable records. The remaining 918 records were excluded because of missing glucose values or differences in measurement timing between the two versions.

The comparison examined notification counts and selected rule behaviors, including low-glucose alerts at glucose values of 70 mg/dL or higher and activity suggestions at glucose values above 250 mg/dL. Because the earlier and revised systems used different rule sets and did not process identical input information, the comparison was descriptive and was not intended to measure clinical effectiveness.

Additional simulations were conducted using alternative random seeds, higher missing-data rates, different health-status group distributions, and the removal of deliberately inserted scenarios. These analyses examined how the software outputs changed under different synthetic data assumptions.

### 2.6 Blood Pressure Notification Strategy Comparison

Following the initial evaluation, a separate simulation analysis was conducted to examine whether different notification strategies could reduce repeated blood pressure reminders. The 2025 AHA/ACC guideline emphasizes the importance of repeated blood pressure measurements and home monitoring for the assessment and ongoing management of hypertension [11]. This provided clinical context for examining how repeated above-target readings could be managed through different notification strategies. The same 901 synthetic blood pressure observations were used for comparison, while patient characteristics, blood pressure measurements, and programmed targets remained unchanged.

Three notification strategies were compared.

Policy A represented the baseline blood pressure notification strategy in the revised rule engine and used a 24-hour cooldown between routine reminders.

Policy B extended the cooldown to 72 hours. Under this policy, another routine blood pressure reminder could be sent only after the longer interval had passed.

Policy C used an episode-based approach. An episode was defined as a period of elevated blood pressure identified by the research algorithm. The policy sent an initial reminder at the first eligible elevated reading of an episode. A follow-up reminder required at least three separate dates with elevated blood pressure readings within the previous seven days, as well as a minimum interval of seven days since the previous blood pressure reminder. An episode ended after two consecutive measured dates with blood pressure within the programmed target.

The notification intervals and episode conditions were selected to compare notification frequency and the coverage of repeated elevated blood pressure readings. These were operational settings for the simulation rather than clinical follow-up schedules.

Policies B and C were evaluated through separate offline simulations and were not implemented as active patient-facing notification policies. Previously recorded higher-priority safety suppressions were preserved, and non-blood-pressure rule outputs were held fixed across the policy comparisons. This allowed the analysis to isolate changes in blood pressure notification delivery.

The main outcomes were the number of blood pressure notifications, repeated notifications within an episode, and the number of algorithm-defined elevated blood pressure episodes receiving at least one notification.

Sensitivity analyses were conducted using alternative fixed cooldown intervals of 48, 96, and 168 hours, along with different follow-up intervals and confirmation requirements for Policy C. Another sensitivity analysis examined how changing the programmed blood pressure threshold affected the classification of readings in the very complex older-adult group.

All comparisons were descriptive and based on deterministic simulation results. The analysis focused on notification frequency and software-defined episode coverage rather than patient outcomes, treatment effectiveness, or clinical safety.

### 2.7 Research Demonstration Interface

A Streamlit-based research interface was developed to demonstrate the revised rule engine using selected records from the synthetic cohort.

The Patient Demo page displays patient characteristics, health measurements, and messages selected by the rule engine. It also includes a separate Researcher View showing individualized targets and rule decisions behind each output. This design was intended to keep patient-facing messages simple while providing enough information to review the decision process.

The interface includes predefined scenarios showing individualized activity suggestions, safety priorities, emergency responses, and repeated notification management.

The Simulation Results page presents the blood pressure notification strategy comparison. Policies B and C are displayed as offline simulation results rather than active patient-facing notification policies.

The project repository is available at https://github.com/celinechen0318/EMD563-Rule-Based-T2D

The interface was developed to demonstrate via video the research framework. No formal usability testing or evaluation with real patients was conducted.

## 3. Results

### 3.1 Synthetic Cohort and Overall System Outputs

The study simulation included 30 synthetic patients over 30 days and produced 2,700 health records. Of these patients, 27 were aged 65 years or older, including 10 healthy older adults, 11 complex older adults, and six very complex older adults. The remaining three patients were included for standard-adult comparison.

The revised rule engine generated 1,248 rule decision records, including 841 pushed notifications, 401 logged decisions, and six suppressed decisions. The system generated an average of 0.93 pushed notifications per patient-day across 900 synthetic patient-days.

Blood pressure reminders were the most common type of notification, with 629 pushes (74.8% of all pushed notifications). The remaining 212 notifications were related to glucose management, medication adherence, activity suggestions, and safety messages.

### 3.2 Rule Verification and Safety-Related Results

All 32 predefined test cases produced the expected rule decisions, including pushed, suppressed, and logged outputs (Table 3). These results showed that the revised engine followed the predefined rules under the tested conditions.

**Table 3.** Glycemic-rule verification and comparable legacy-system outputs.

| Software measure | Legacy | Revised |
|---|---|---|
| Prespecified implementation scenarios matched | — | 32/32 |
| Full cohort: glucose <70 mg/dL with safety push | — | 5/5 |
| Full cohort: low-glucose alert at glucose ≥70 mg/dL | — | 0 |
| Full cohort: low-glucose + missed-medication pushes together | — | 0 |
| Matched subset: low-glucose alert at glucose ≥70 mg/dL | 4 | 0 |
| Matched subset: exercise prompt at glucose >250 mg/dL | 2 | 0 |
| Matched subset: pushed notifications (1,782 readings) | 887 | 779 |

Safety counts summarize predefined software behavior, not independently adjudicated clinical outcomes.

In the full synthetic cohort, five glucose readings were below 70 mg/dL. All five triggered a low-glucose or emergency safety notification. No readings at or above 70 mg/dL triggered a low-glucose alert. Consistent with the predefined activity eligibility rule, none of the five readings above 250 mg/dL generated an activity suggestion.

Conflicting rules were also handled according to the predefined order of priority. When low glucose and missed medication occurred at the same time, the safety message was prioritized, and the medication reminder was suppressed. When confusion was recorded with very low glucose, the emergency rule took priority over the standard low-glucose rule.

For the 17 records with missing glucose values, the system recorded missing-data decisions rather than generating glucose-based intervention messages.

### 3.3 Comparison Between the Earlier and Revised Rule Engines

The earlier and revised engines were compared using 1,782 records that met the comparability criteria described in Section 2.5.

In the comparable subset, the earlier engine generated four low-glucose alerts when glucose was at or above 70 mg/dL, while the revised engine generated none (Table 3). The earlier engine also generated two activity prompts when glucose was above 250 mg/dL, compared with zero in the revised engine.

The number of pushed notifications decreased from 887 in the earlier engine to 779 in the revised engine. However, the two engines used different rule sets and did not support exactly the same types of messages. Therefore, these differences reflected changes in software behavior rather than changes in clinical effectiveness.

### 3.4 Blood Pressure Notification Patterns

Among the 901 simulated blood pressure measurements, 634 (70.4%) met or exceeded the programmed thresholds. The percentage of above-target measurements differed across health-status groups (Figure 1).

**Figure 1.**
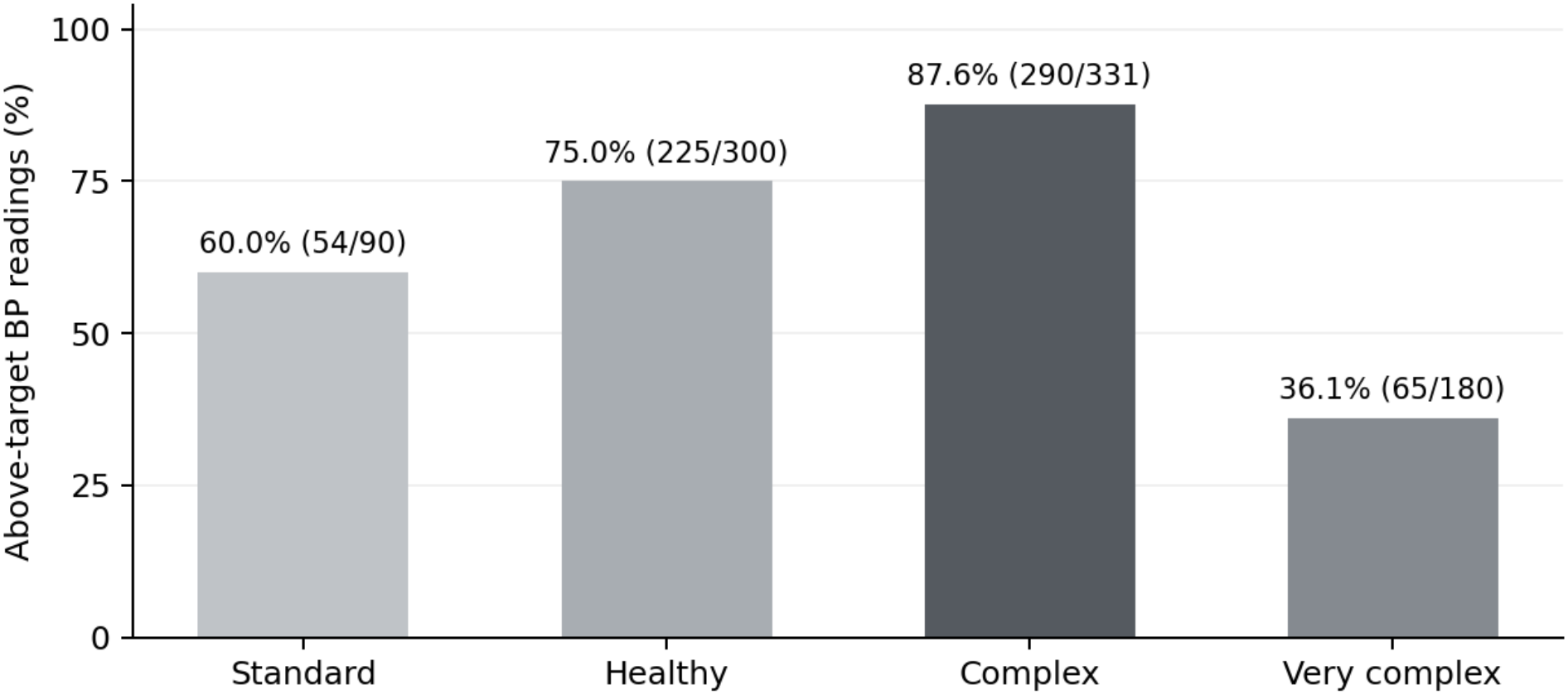
Proportion of simulated blood pressure readings above programmed targets by health-status group. The x-axis represents the four programmed health-status groups: standard adults, healthy older adults, complex older adults, and very complex older adults. The y-axis represents the percentage of blood pressure (BP) measurements classified as above target within each group. Each bar shows the corresponding percentage, with the number of above-target measurements and the total number of measurements indicated in parentheses. A measurement was classified as above target if systolic BP or diastolic BP met or exceeded its programmed threshold. The thresholds were 130/80 mmHg for standard adults, healthy older adults, and complex older adults, and 140/90 mmHg for very complex older adults. Applying a threshold of 130/80 mmHg to the same 180 measurements in the very complex group would increase the proportion of above-target readings from 36.1% (65/180) to 75.0% (135/180). All 901 BP measurements were synthetic. The percentages reflect both the simulated BP distributions and the programmed thresholds and should not be interpreted as estimates of hypertension prevalence.

In the complex older-adult group, 290 of 331 measurements (87.6%) were above target. The corresponding percentages were 75.0% (225/300) for healthy older adults, 60.0% (54/90) for standard adults, and 36.1% (65/180) for very complex older adults.

These differences reflected both the programmed blood pressure thresholds and the distribution of simulated blood pressure measurements. The threshold for very complex older adults was less restrictive (140/90 mmHg) than for the other groups (130/80 mmHg).

Under the original 24-hour notification policy, the system generated 629 blood pressure reminders. Because blood pressure was mostly measured once daily in the morning, the 24-hour cooldown did not prevent reminders from being sent on consecutive days. This led to the comparison of alternative notification strategies.

### 3.5 Comparison of Blood Pressure Notification Strategies

The same 901 synthetic blood pressure measurements were used to compare three blood pressure notification strategies (Table 4).

**Table 4.** Exploratory BP notification strategy comparison (901 synthetic BP measurements).

| Measure | A · 24 h | B · 72 h | C · Episode |
|---|---|---|---|
| BP-01 notifications | 629 | 247 | 137 |
| Reduction relative to A | — | 60.7% | 78.2% |
| Within-episode repeated notifications | 568 | 186 | 76 |
| Episodes with ≥1 notification | 61/61 | 61/61 | 61/61 |
| All-rule pushes, including 212 fixed non-BP | 841 | 459 | 349 |

Policy C is a separate simulation replay, not a deployed rule. Each C episode is eligible for an initial notification by design.

Policy A, which used the original 24-hour cooldown, generated 629 blood pressure notifications. Policy B, which extended the cooldown to 72 hours, generated 247 notifications, representing a 60.7% reduction compared with Policy A. Policy C, which used an episode-based approach with conditional follow-up reminders, generated 137 notifications, representing a 78.2% reduction.

The number of repeated notifications within elevated blood pressure episodes also decreased across the three strategies. Policy A generated 568 repeated notifications, compared with 186 under Policy B and 76 under Policy C.

All three strategies generated at least one notification for each of the 61 elevated blood pressure episodes identified by the research algorithm. However, these episodes were defined by the software, and notification coverage was not evaluated against independently identified clinical events.

When the 212 unchanged non-blood-pressure notifications were included, the total numbers of pushed notifications were 841, 459, and 349 for Policies A, B, and C, respectively.

Policies B and C were evaluated through separate offline simulations. Policy A remained the active strategy in the patient-facing demonstration system.

### 3.6 Sensitivity Analyses

Sensitivity analyses examined the effects of alternative synthetic data settings, blood pressure notification parameters, and programmed blood pressure thresholds.

Two alternative random seeds produced 581 and 743 pushed notifications, compared with 841 under the baseline configuration. Removing the deliberately inserted scenarios resulted in 837 notifications, while increasing the missing-data probabilities resulted in 838. Changing the distribution of patient health-status groups produced 794 notifications.

Across these simulation settings, all glucose readings below 70 mg/dL triggered the expected safety notifications. No low-glucose alerts were generated for readings at or above 70 mg/dL, and no exercise suggestions were generated when glucose exceeded 250 mg/dL.

For the blood pressure strategy comparison, different fixed cooldown intervals resulted in different numbers of notifications and episodes covered (Figure 2). A 48-hour interval generated 347 notifications and covered all 61 episodes. A 96-hour interval generated 194 notifications and covered 56 of 61 episodes, while a 168-hour interval generated 124 notifications and covered 49 episodes.

**Figure 2.**
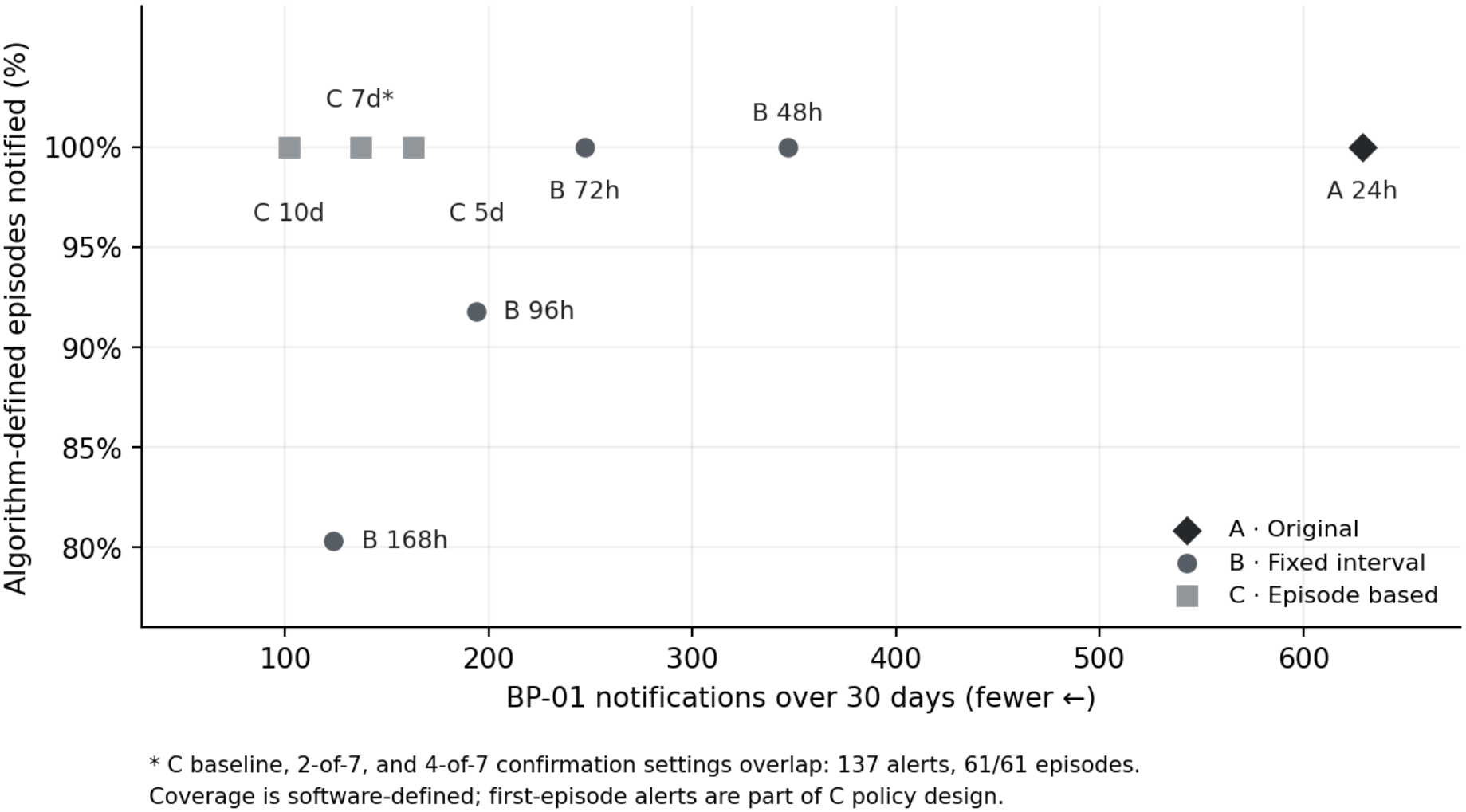
Blood pressure notification volume versus coverage of algorithm-defined elevated blood pressure episodes. The x-axis represents the total number of BP-01 notifications generated over the 30-day simulation period, and the y-axis represents the percentage of the 61 algorithm-defined elevated blood pressure (BP) episodes that received at least one notification. Each marker represents a notification strategy or parameter setting evaluated using the same 901 synthetic BP measurements. The diamond represents Policy A, the original 24-hour cooldown strategy. Circles represent fixed-interval strategies (Policy B) with cooldowns of 48, 72, 96, and 168 hours. Squares represent episode-based strategies (Policy C) with minimum follow-up intervals of 5, 7, and 10 days. The asterisk indicates overlapping results for the baseline Policy C and variants requiring two or four elevated measurement dates within seven days, each generating 137 notifications and covering all 61 episodes. The abbreviations h and d denote hours and days, respectively. Policies B and C were evaluated through offline simulations. Episode coverage is a software-defined measure, and an initial eligible notification is part of the design of Policy C. Therefore, the observed notification volume and episode coverage cannot establish the clinically optimal notification strategy.

For the episode-based strategy, shortening the follow-up interval to five days generated 163 notifications. Extending the interval to ten days reduced the number to 102, while all 61 algorithm-defined episodes still received at least one notification.

Changing the confirmation requirement to two or four elevated measurement dates within seven days produced the same 137 notifications as the baseline Policy C in this cohort.

A separate threshold sensitivity analysis was conducted for the very complex older-adult group. Under the programmed threshold of 140/90 mmHg, 65 of 180 measurements (36.1%) were above target. Applying a threshold of 130/80 mmHg to the same measurements increased the number to 135 (75.0%).

### 3.7 Research Demonstration Interface

The Streamlit prototype displayed patient-facing messages and detailed rule decisions in separate views. The Simulation Results page presented the offline comparison of blood pressure notification strategies, while Policies B and C remained inactive in the patient-facing demonstration.

## 4. Discussion

### 4.1. Distinctive Features and Potential Advantages

The main distinction of the proposed framework is its focus on what information should be communicated to patients, when it should be communicated, and when it should be withheld. The framework is designed to reduce the decision-making burden of older adults with type 2 diabetes by combining individualized health targets, actionable feedback, safety prioritization, and selective notification delivery in a transparent rule-based system.

The clearest quantitative advantage is notification efficiency. In the main simulation, extending the routine blood pressure reminder cooldown from 24 to 72 hours reduced notifications from 629 to 247 (60.7%), while an episode-based policy reduced them to 137 (78.2%). All three policies delivered at least one reminder for each of the 61 algorithm-defined elevated blood pressure episodes. The alternative policies were evaluated offline; the demonstration uses the 24-hour baseline. Episode coverage is a software-defined measure, partly ensured by the episode-based policy design, rather than a clinical outcome.

The framework also prioritizes safety messages over competing routine reminders. For example, when low glucose and missed medication occur together, the low-glucose message takes priority. Patients receive short, actionable messages, while a separate researcher view displays the underlying rules and decisions. The intended benefit is simpler, more relevant guidance; clinical superiority and reduced patient burden have not yet been established.

### 4.2 Principal Findings

The results showed that the revised engine followed the predefined rules in all 32 verification cases, handled conflicting notifications according to safety priorities, and recorded rule outputs that allowed each decision to be reviewed. The revised engine also differed from the earlier engine in how it handled glucose-related messages.

Specifically, the revised engine did not generate low-glucose alerts for readings at or above 70 mg/dL or activity suggestions for readings above 250 mg/dL in the comparable records. These results showed that the revised rules addressed selected issues identified in the earlier engine. However, because the two engines used different rule sets, the differences should not be interpreted as improvements in clinical outcomes.

A high number of routine blood pressure reminders was also observed under the original notification strategy. Alternative strategies reduced the number of notifications while still sending at least one reminder for each algorithm-defined elevated blood pressure episode in the main comparison. This suggests that notification frequency can be adjusted without necessarily reducing this measure of episode coverage. However, it remains unclear which strategy would be most appropriate for real patients.

### 4.3 Individualized Rules and Safety Prioritization

Individualized targets were an important part of the framework. According to the ADA, treatment goals for older adults with diabetes should consider health status, functional ability, and the risk of hypoglycemia [1, 2]. The framework assigned different targets to synthetic patients according to their programmed health-status groups. Blood pressure thresholds were also informed by ADA recommendations, with less restrictive targets for very complex older adults [1, 7].

However, simplified classification criteria and study-defined thresholds were used. These choices allowed the rules to be applied consistently across synthetic patients, but they did not reflect the full clinical process of determining individualized targets. In practice, these decisions would also require clinical assessment and consideration of patient preferences.

The system also distinguished between individualized glucose targets and low-glucose safety thresholds. A glucose reading could be below a patient’s individual target without being classified as hypoglycemia. When glucose was below 70 mg/dL, safety rules were applied, while additional symptoms such as confusion could trigger an emergency message. Less urgent reminders were also withheld when they conflicted with higher-priority safety messages.

Because the system used predefined rules, each decision could be traced to the conditions that triggered it. This made it possible to review why a message was pushed, suppressed, or logged. In all 32 verification cases, the rule decisions matched the expected software outputs. However, these results did not establish the clinical validity or safety of the messages.

The activity suggestion rule also showed the difference between guideline-informed management and research assumptions. The revised engine required additional conditions, including the absence of symptoms and a simulated activity eligibility flag, before generating a gentle activity suggestion. This prevented activity suggestions from being triggered by glucose and sedentary status alone. However, the eligibility flag was simulated and did not represent approval from a healthcare professional.

### 4.4 Notification Frequency and the Choice of Strategy

Notification management was another focus of the exploratory analysis. Previous research on clinical decision support systems has discussed repeated alerts, alert fatigue, and the need to manage information presented to clinicians [5, 6]. Although these findings cannot be directly applied to patient-facing diabetes interventions, they provide a reason to examine whether repeated notifications are necessary.

Under the original strategy, Policy A, the cooldown for routine blood pressure reminders was 24 hours. Since simulated blood pressure readings were generally recorded once per day, reminders could still be sent on consecutive days. As a result, blood pressure reminders accounted for a large proportion of notifications generated by the system.

Policies B and C were explored as alternatives. Extending the cooldown to 72 hours reduced blood pressure reminders by 60.7%, while the episode-based approach reduced them by 78.2%. Both strategies maintained notification coverage for all 61 algorithm-defined elevated blood pressure episodes in the main simulation.

However, fewer notifications do not necessarily mean better care. A longer cooldown may reduce repeated notifications, but it could also delay a reminder that would be useful to a patient. Similarly, an episode-based approach may reduce repeated notifications during an ongoing period of elevated blood pressure, but the appropriate timing of follow-up reminders remains uncertain.

The sensitivity analyses further illustrated this issue. Fixed cooldown intervals of 96 and 168 hours reduced the number of notifications but did not cover every episode. In contrast, extending the follow-up interval of Policy C to ten days generated only 102 notifications while maintaining coverage of all 61 episodes. Since Policy C was designed to send an initial eligible reminder for each episode, episode coverage alone was not sufficient to determine the optimal follow-up interval.

Therefore, Policy A was retained in the patient-facing demonstration, while Policies B and C remained offline comparison strategies. The simulations showed how different policies affected notification frequency and algorithm-defined episode coverage, but they did not provide sufficient evidence to identify a clinically optimal strategy.

Further evaluation would need to consider when notifications are delivered, whether they are useful to patients, and their potential effects.

### 4.5 Sensitivity to Simulation Assumptions

The sensitivity analyses showed that notification counts varied depending on the assumptions used to generate patient profiles and health measurements. Different random seeds, missing-data probabilities, and health-status group distributions resulted in different numbers of notifications. This was expected because the rule engine responded to the measurements and patient characteristics included in each simulated dataset.

However, the tested glucose safety rules continued to produce the expected outputs across these simulation settings. Glucose readings below 70 mg/dL triggered the expected safety notifications, while readings at or above 70 mg/dL did not generate low-glucose alerts. These findings showed that the tested rule behavior remained consistent under the examined conditions, but they did not establish clinical safety.

The blood pressure threshold analysis also demonstrated how target selection affected the results. For the very complex older-adult group, changing the threshold from 140/90 to 130/80 mmHg increased the proportion of above-target readings from 36.1% to 75.0%, using the same observations.

This finding highlights the importance of individualized targets in a rule-based system. It also shows why notification counts should be interpreted in relation to how above-target measurements are defined. Since patient measurements were generated using research assumptions, differences between health-status groups should not be interpreted as differences in actual hypertension prevalence or clinical risk.

### 4.6 Research Demonstration Interface

The research interface separated short patient-facing messages from detailed rule information for researcher review. This design was informed by previous research on interface design for older adults [4]. However, usability, patient understanding, and cognitive burden were not evaluated with real users.

### 4.7 Relationship to Existing Tools

Fleming et al. citing a review of approximately 370 glucose self-management apps, noted that most did not provide real-time decision support or situation-specific guidance [12]. The report also emphasized the importance of age-appropriate recommendations, which aligns with our use of ADA-based individualized targets for older adults.

Bonoto et al. reported that app-based interventions were associated with a mean HbA1c difference of −0.44 percentage points compared with control groups [13]. However, the mean participant age was below 60 years in most studies, and only five of the 13 studies reported hypoglycemic episodes. These findings further motivate our focus on older adults and explicit safety prioritization. The review also highlighted the benefits of access to healthcare professionals, a feature not currently included in our prototype.

The Healum app described in the NIHR case study focuses on clinician-supported personalized care, whereas our framework focuses on transparent rule-based decision-making, safety prioritization, and selective notification delivery for older adults.

### 4.8 App Feature Comparisons

The following table summarizes how the current prototype addresses the ten identified gaps in existing diabetes apps.

Clinical and Actionable Gaps

| Identified gap | Status | Current framework |
|---|---|---|
| Real-time decision support | Implemented in prototype | Rule-based, context-specific feedback from available records; no live device monitoring or automated medication dosing. |
| EHR integration | Not implemented | Standalone research database; no connection to clinical records. |
| Clinical validation and regulation | Software verification only | All 32 predefined verification cases produced expected rule outputs; clinical validation remains future work. |
| High manual entry burden | Not addressed | Uses synthetic records; no automatic device synchronization. |
| Poor usability and user fatigue | Partially addressed | Short messages, simplified display, safety priorities, and simulated notification reduction. |
| Cross-brand interoperability | Not implemented | No integration with external medical devices or commercial platforms. |

Personalization and Equity Gaps

| Identified gap | Status | Current framework |
|---|---|---|
| Adaptive coaching | Partially addressed | Individualized, context-dependent feedback using predefined rules, not adaptive learning. |
| Cultural and linguistic tailoring | Not implemented | Fixed English-language message templates. |
| Accessibility and cost barriers | Partially addressed in design | Designed around older adults’ needs; separates concise patient messages from detailed researcher outputs. Cost and access remain untested. |
| Clear data privacy policies | Not implemented for clinical use | Only synthetic data are used. Clinical privacy and security measures remain future work. |

Overall, the framework addresses selected gaps in actionable decision support, individualized targets, and notification management. The publicly available implementation provides a reproducible basis for further development, clinical review, and evaluation.

## 5. Limitations and Future Directions

This study has several limitations. First, the study was conducted using synthetic data from 30 patients over 30 days. Patient characteristics and health measurements were generated using predefined assumptions rather than distributions estimated from real patient data. Therefore, the results describe software behavior under simulated conditions and may not represent how the system would perform with actual patients. Future work could compare the simulated glucose and blood pressure measurement patterns with real-world longitudinal data to assess their clinical plausibility.

Second, all 32 predefined verification cases produced the expected outputs. However, these tests only confirmed that the software followed the specified rules under the tested conditions. The patient classification criteria, study-defined thresholds, and intervention messages have not been independently reviewed by clinical professionals. Clinical review is needed to assess whether these rules and messages are appropriate for patient care.

Third, the blood pressure notification analysis focused on notification frequency and the coverage of elevated blood pressure episodes defined by the algorithm. The simulation could not determine whether fewer notifications would be more useful or safer for patients. Moreover, episode coverage alone was not sufficient to determine the appropriate timing of follow-up reminders.

Finally, the Streamlit application was developed as a research prototype and was not evaluated with real users. Therefore, the study did not assess usability, patient understanding, cognitive burden, or the effects on diabetes self-management behavior.

Future research should first focus on clinical review of the rule definitions, thresholds, and patient-facing messages. If the framework is considered appropriate for further evaluation, studies involving older adults could examine its usability, responses to repeated notifications, and differences across health-status groups. Further clinical evaluation would be necessary before considering the system for patient care.

## 6. Conclusion

This study developed and evaluated a rule-based digital intervention framework for older adults with type 2 diabetes using synthetic patient data. The framework incorporated individualized health targets, safety priorities, and notification management to generate traceable patient-facing messages. The revised rule engine produced the expected outputs in all 32 predefined verification cases and addressed selected issues identified in the earlier version. The simulation also showed that alternative blood pressure notification strategies could substantially reduce repeated reminders while providing at least one notification for each algorithm-defined elevated blood pressure episode in the main comparison. However, fewer notifications and consistent rule outputs do not necessarily indicate better clinical outcomes or patient safety. Overall, the findings demonstrate how a transparent rule-based framework can be developed and evaluated under controlled simulation conditions.

Further clinical review and evaluation with real patients would be necessary before considering the system for clinical use.

## Availabilities of Computer Codes and Video Demonstrations

The computer programs generated simulated data and the interactive App, as well as a video demonstration have been deposited in the GitHub Repository: https://github.com/celinechen0318/EMD563-Rule-Based-T2D

## Data Availability

The source code for synthetic data generation and the research application is available at https://github.com/celinechen0318/EMD563-Rule-Based-T2D. The generated datasets are available upon reasonable request to the authors.

## Acknowledgements

This project was performed by Celine Chen towards the degree in Master of Science at Yale Graduate School of Arts and Sciences, under the supervisions of Drs. Weinberger and Hoh. Artificial Intelligence (AI) Use Disclosure: ChatGPT (OpenAI) was used as an assistive tool during this project, including support with Python code development and debugging, project documentation, and drafting and revising parts of this report. The author reviewed the implemented rules, simulation results, and references and was responsible for the final research content. The intervention evaluated in this study used predefined Python rules and fixed message templates. No large language model (LLM) or QLoRA fine-tuning was implemented in the evaluated system.

---

Figure 1. Simulated above-target BP readings by programmed health-status group.

Rates depend on both group-specific synthetic blood pressure distributions and thresholds. The very complex group used 140/90 mmHg; reassessing the same 180 readings at 130/80 mmHg would change the above-target count from 65 to 135 (75.0%).

Figure 2. BP notification volume versus coverage of algorithm-defined elevated-BP episodes.

All points use the same frozen BP records. The 10-day C variant (102 pushes, 61/61 episodes) sends fewer messages than default C (137, 61/61), showing that episode coverage alone cannot determine the best follow-up interval.

